# The Effects of Pembrolizumab Schedule on Combination of Anti-CD3 x Anti-HER2 Armed Activated T Cells and Pembrolizumab in phase II Clinical Trial for Metastatic Breast Cancer: Induction of Cytotoxic T cells and Modulation of Cytokines/Chemokines and Biomarkers

**DOI:** 10.64898/2026.12.15.26366014

**Authors:** Lawrence G. Lum, Patrick Dillon, Christiana Brenin, Trish Millard, Emily Nguyen, Zoe Begun, Jessica Kassay-McAllister, Dana Schalk, Amy Schienschang, Molly Owens, Ashley Lamont, Cara Hanby, Qin Liu, Archana Thakur

## Abstract

**Background:** Earlier phase I/II trials suggested that anti-CD3 × anti-HER2 bispecific antibody (HER2Bi)-armed activated T cells (HER2 BATs) improved overall survival (OS) and induced endogenous antitumor immunity in metastatic breast cancer (MBC). This study asked whether adding the checkpoint inhibitor pembrolizumab (PBZ) to HER2 BATs would be safe, enhance anti-breast cancer responses, and improve survival.

**Methods:** Patients with MBC received eight infusions of HER2 BATs and up to three infusions of PBZ on 3 schedules: Schedule #1 (PBZ after the 8th infusion); Schedule #2 (PBZ after the 5^th^ and 8^th^ infusions); and Schedule #3 (PBZ before the 1^st^, after the 5^th^ and 8^th^ infusions).

**Results:** The combination of PBZ and HER2 BATs was administered to 17 evaluable patients who received a mean of 4.7 prior lines of therapy (LOT) and were found safe with no dose-limiting toxicities. Median OS was 17.0 months (range, 2.0-52.0 months), and median progression free survival (PFS) was 5.0 months. Schedule #3 induced increased anti-tumor CTL activity directed to SKBR3, MDA-MB-231, and K562 targets as measured by IFN-γ EliSpots. Levels of IFN-γ and TNF-α increased and levels of GM-CSF, IL-6, IL-8, MIP-1β, RANTES, GRO-α, CD40L, and PDGF-AB/BB generally decreased from Schedule #1 to Schedule #3.

**Conclusions:** The addition of PBZ to infusions of HER2 BATs was safe and induced anti-breast cancer CTL activity against SK-BR-3 and MDA-MB-231 and K562 targets. These findings provide a rationale for further studies combining HER2 BATs with checkpoint inhibition in women with HER2-positive or HER2-negative MBC.

## Introduction

In the United States, the 5-year survival of patients with metastatic breast cancer (MBC) is approximately 26% (*1*) and approximately 170,000 women are living with the disease in 2025 (*2*). When metastasis is detected, the median overall survival (OS) drops to a range of 18-24 months (*3*). PFS of HER2+ MBC patients who have failed more than 2 lines of chemotherapy (LOT) is 7.9 months (*4*). Patients with HR+/HER2− MBC who failed more than 3 LOT have an OS of 8.1 (France study) or 9.6 months (German Study) (*5*). These dismal results for MBC patients drive the need for developing more potent, non-toxic combination therapies.

In a phase I study, anti-CD3-activated T cells (ATC) armed with an anti-CD3 × anti-HER2 bispecific antibody (HER2 BATs) were administered to women with both HER2-positive and HER2-negative MBC who had failed trastuzumab and multiple LOT, resulting in OS of 57 and 27 months, respectively (*6*). HER2 BATs not only mediated high levels of in vitro cytotoxicity against breast cancer cell lines with high and low HER2-expressing breast cancer lines (*6, 7*), but in vivo studies also showed that HER2 BATs trafficked to tumors and induced endogenous anti-breast cancer cytotoxicity and anti-tumor cytokines profiles (*6, 8*). In a subsequent phase II study of 32 patients with HER2-negative, hormone receptor-positive MBC who had failed a mean of 3.7 LOT, median OS was 15.2 months (*7*). Because PBZ has demonstrated clinical benefit in both early-stage and advanced triple-negative breast cancer (*9–11*), we hypothesized that adding PBZ to HER2 BATs would enhance their antitumor activity.

This study addressed two questions: 1) Is the combination of HER2 BATs and PBZ safe in patients with HER2-positive or HER2-negative MBC, and is the combination clinically effective? and 2) Is there an optimal schedule for PBZ administration that enhances endogenous cytotoxic T-lymphocyte (CTL) responses and serum cytokine profiles directed against breast cancer? We hypothesized that combining PBZ with HER2 BATs would be safe and would enhance endogenous antitumor activity and antitumor cytokine responses in patients with MBC.

## Patients and Methods

### Treatment Plan

Patients with MBC were enrolled in a phase I/II clinical trial at the University of Virginia Comprehensive Cancer Center (UVACCC) in Charlottesville, Virginia between October 2016 and November 2025. Protocol UVA IRB-HSR#19406 was approved by the UVA Institutional Review Board, registered at ClinicalTrials.gov (NCT03272334), and conducted in accordance with the Declaration of Helsinki. The study was monitored by the UVA Data and Safety Monitoring Committee. All patients provided written informed consent. FDA Investigational New Drug Application BB#9985 supported the study.

### Phase I/II clinical trial design

In the phase I portion of the trial, 17 evaluable patients with MBC received eight HER2 BATs infusions twice weekly over 4 weeks in combination with 200 mg PBZ (**Fig. 1A**). The tolerability of three PBZ schedules was evaluated using a 3 + 3 dose-escalation design: Schedule #1, one PBZ infusion after the eighth BATs infusion (PBZ #3); Schedule #2, two PBZ infusions after the fourth and eighth BATs infusions (PBZ #2 and #3); and Schedule #3, three PBZ infusions, with the first given one week before the first BAT infusion and the second and third given after the fourth and eighth BATs infusions, respectively (PBZ #1, #2, and #3). Blood samples were obtained at baseline (BL), before BATs infusion #1 (PreInf1), before BATs infusion #5 (PreInf1), and 1 month after PBZ #3 (1 M post-PBZ Schedule #3). A dose-expansion cohort (DEC) was opened using the maximum tolerated dose (MTD) to confirm the toxicity profile and estimate PFS and OS (**Fig. 1B**).

**Figure 1.**
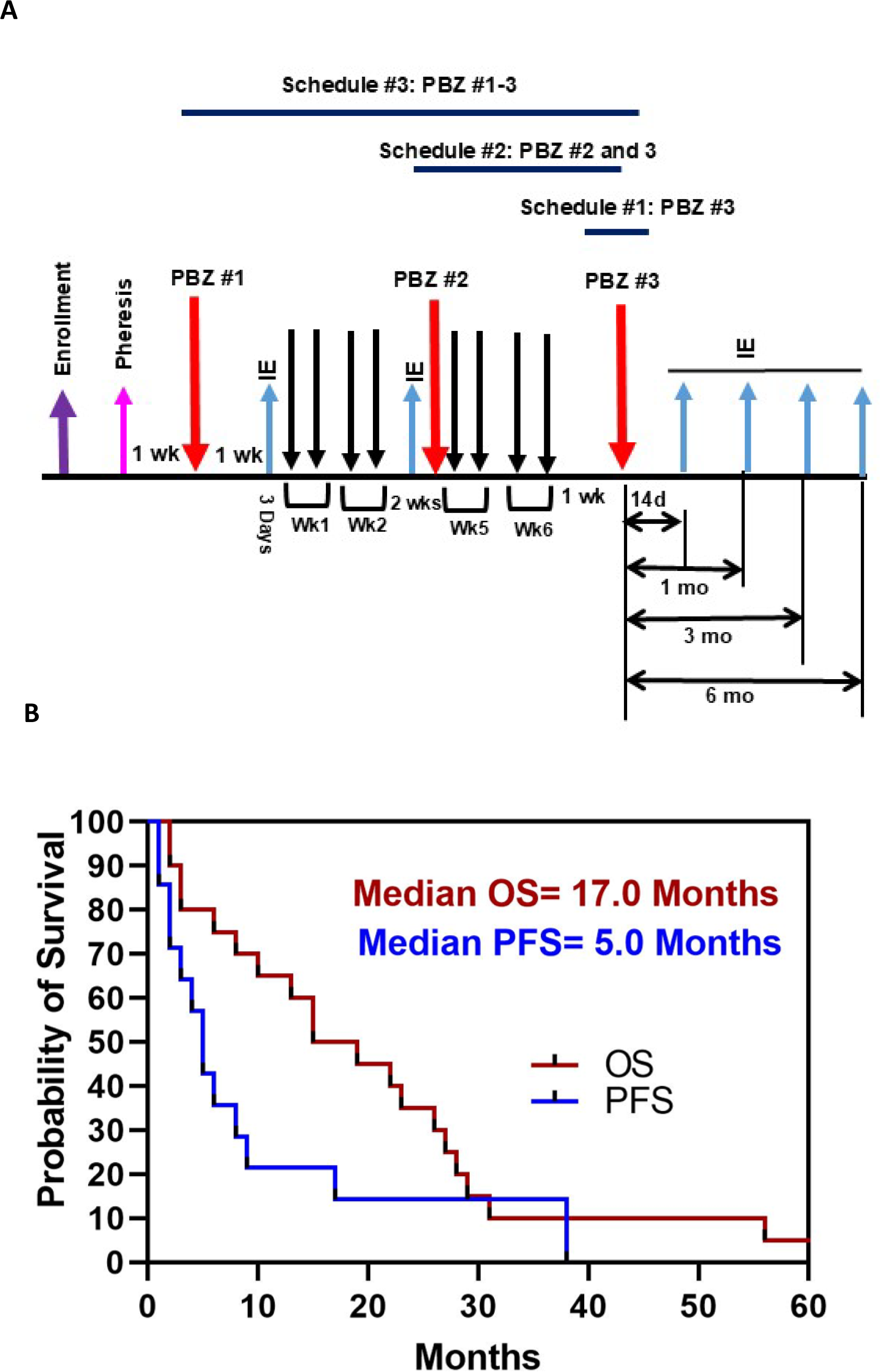
**A:** Protocol schema showing Schedule #1, Schedule #2, and Schedule #3, with PBZ administered after the eighth BAT infusion (Schedule #1), after the fourth and eighth BAT infusions (Schedule #2), or one week before the first BAT infusion and after the fourth and eighth BAT infusions (Schedule #3). IE = blood draws for immune evaluations and serum cytokine/chemokine analyses. **Figure 1B**: Kaplan-Meier (K-M) survival curves showing overall survival (OS) and progression free survival (PFS)

### Eligibility

Eligible participants were at least 18 years of age and had histologically confirmed metastatic breast cancer, had received at least two prior lines of therapy (chemotherapy or hormonal therapy), regardless of hormone receptor or HER2 status, had an ECOG performance status of 0–1, and had a life expectancy of at least 3 months. Adequate organ function was required within 10 days of study entry. Women of childbearing potential were required to have a negative pregnancy test within 10 days of study entry and to use an adequate method of contraception.

### Exclusions

Patients were excluded if they had another malignancy within 5 years, except for basal or squamous cell carcinoma treated with curative intent or cervical carcinoma in situ. Additional exclusion criteria included hypersensitivity to PBZ, immunodeficiency, unresolved non-laboratory adverse events from prior therapy except grade ≤2 neuropathy, active CNS disease, active autoimmune disease or infection within the previous 2 years, a history of (non-infectious) pneumonitis or interstitial lung disease, prior treatment with a checkpoint inhibitor, known HIV or tuberculosis, active hepatitis B or C infection with detectable viral load, received a live vaccine within 30 days before study entry, or significant cardiac disease.

### Production of HER2Bi

Apheresis products were activated with OKT3 and expanded in complete medium containing IL-2, as previously described (*6*). Briefly, OKT3 (Miltenyi, Auburn, CA, USA) was chemically heteroconjugated with trastuzumab (Herceptin, Genentech) (6,8). OKT3 was cross-linked with Traut’s reagent, and trastuzumab was cross-linked with sulfosuccinimidyl-4-(N-maleimidomethyl)cyclohexane-1-carboxylate (Sulfo-SMCC). The two cross-linked monoclonal antibodies were then heteroconjugated overnight to produce HER2Bi.

### Phenotyping of Pre and Post Therapy

PBMC from pre and post therapy time points were stained for CD3^+^, CD4^+^, CD8^+^, CD25^+^, CD45RO^+^, CD45RA^+^, CD19^+^, CD20^+^, CD56^+^, CD127^+^, CD11b^+^, CD33^+^, and HLA-DR^+^ cells by flow cytometry and analyzed for T cell subsets, NK cells, B cells, T regulatory cells (Tregs) and myeloid derived suppressor cells (MDSC). Cryopreserved PBMC from the time of leukapheresis served as baseline controls.

### IFN-γ EliSpots as a Surrogate of Antitumor CTL Activity

The number of tumor-specific CTLs was assessed using fresh patient PBMCs stimulated with SK-BR-3 and MDA-MB-231 breast cancer targets and K562 cells as an NK-cell target. IFN-γ EliSpots were used to assess CD8-mediated memory CTL activity and CD4-mediated helper responses. IFN-γ EliSpots produced by PBMCs were assessed after 18 hours of stimulation with SK-BR-3 or K562, as well as for spontaneous IFN-γ production, at an effector-to-target (E:T) ratio of 1:1, as previously described (*6*).

### Serum and Cytokines

Serum cytokines and chemokines were quantified using a 45-plex human cytokine Luminex assay (R&D Systems) on a Bio-Plex system (Bio-Rad Laboratories, Hercules, CA) for IL-1β, IL-1RA, IL-2, IL-2R, IL-4, IL-5, IL-6, IL-7, IL-8, IL-13, IL-17, TNF-α, IFN-α, IFN-γ, GM-CSF, MIP-1α, MIP-1β, MIP-3β, IP-10, RANTES, and MCP-1. Levels were calculated from a standard curve; the limit of detection was <10 pg/ml. Cytokine levels <10 pg/ml were considered negative or background. All reported levels were above background.

### Statistical Analysis

Kaplan–Meier methods were used to estimate PFS and OS. Immune parameters are presented as changes from baseline or as raw values measured after BAT infusions and were analyzed using the Mann Whittney and Wilcoxon signed-rank test. Fisher’s exact test was used for contingency comparisons.

## Results

### Patient Characteristics

Seventeen evaluable patients included 4 with HER2-positive disease and 13 with HER2-negative, ER/PR-positive disease (**Table I**).

**Table I:**
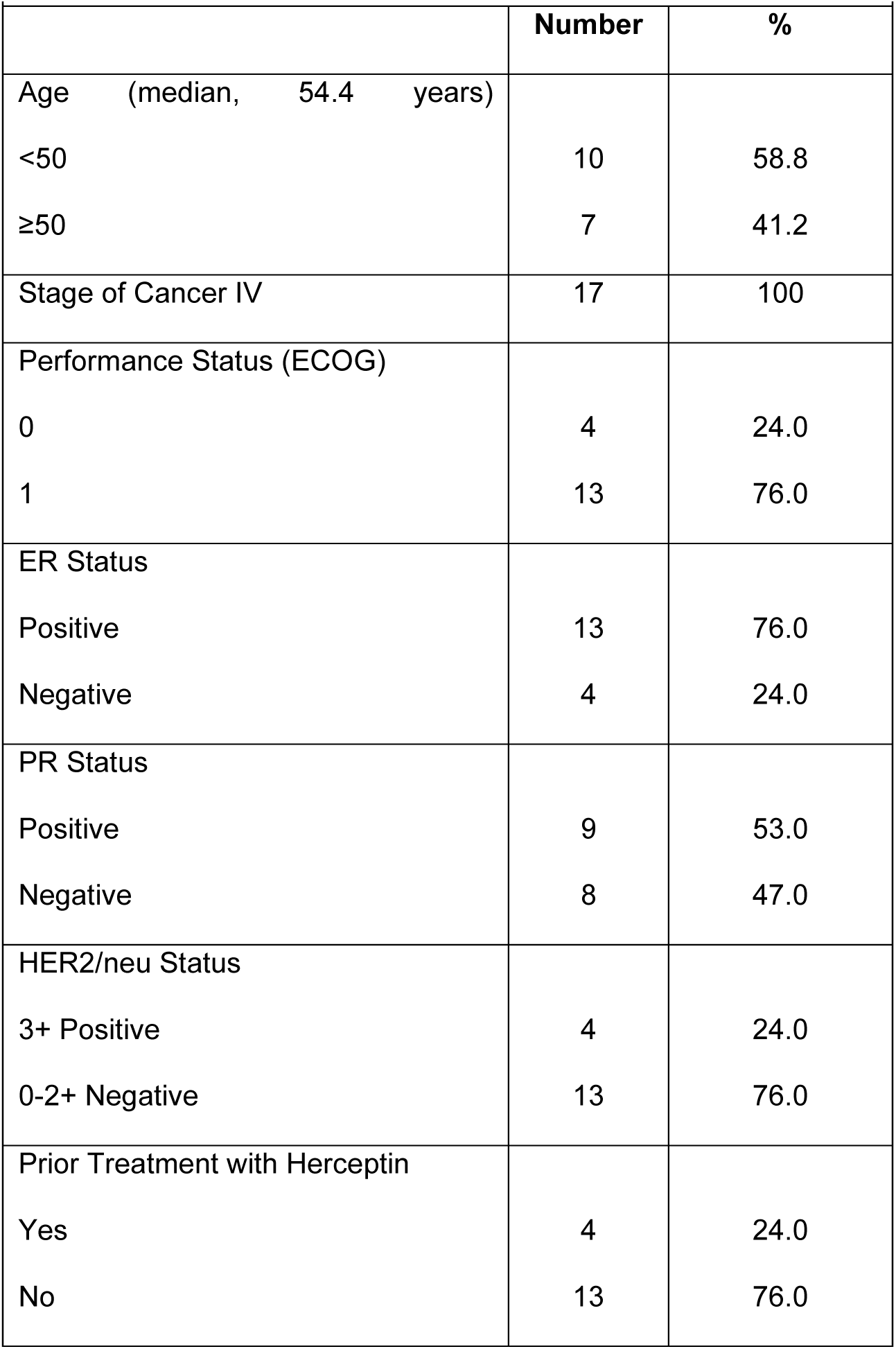
Patient Characteristics.

### Phenotyping and Potency of the HER2 Product

Cell-product viability, proportions of CD3+, CD4+, and CD8+ T cells, CD4/CD8 ratios, and cytotoxic activity are summarized in **Fig. 2**. No correlations were observed between product phenotype, CD4/CD8 ratio, or cytotoxic activity and patient outcomes.

**Figure 2:**
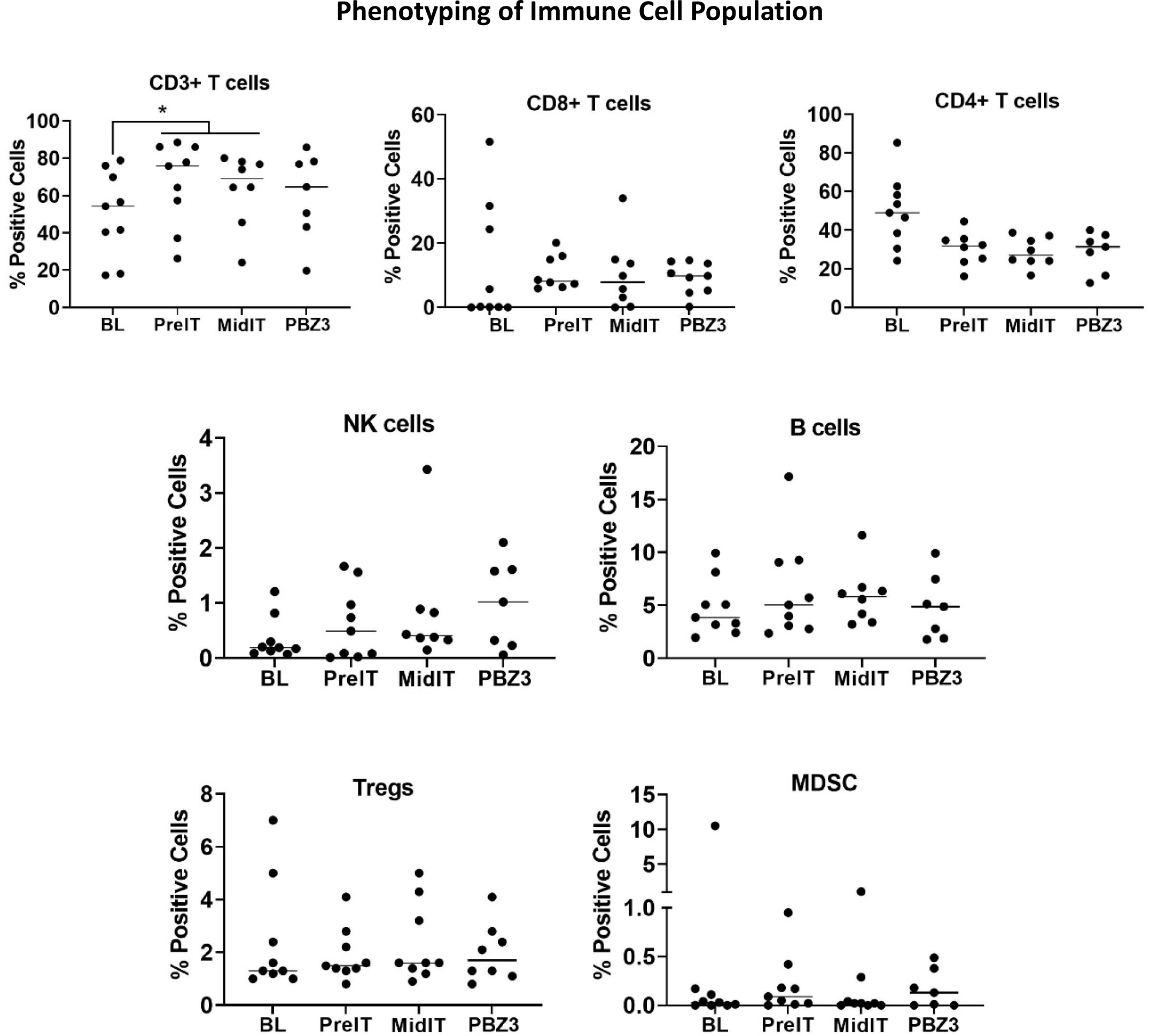
Shows the phenotyping for CD3, CD4, CD8, Tregs, MDSC and B cells at baseline, preInf1, preInf5 and 1 month post PBZ3 (PBZ3) from 9 patients at the designated time points. No significant differences observed for T cell subsets (CD4 and CD8 T cells), NK cells B-cells, Tregs and MDSC at postIT time points compared to preIT baseline except for CD3 T cells. CD3 T cells were significantly higher (p<0.01) at pre infusion #1 (PreInf1) and pre infusion #5 (PreInf5) time point compared to baseline (BL).

### Clinical Status

A total of 20 patients enrolled were evaluated for safety, feasibility of T-cell expansion, immune effects of the various PBZ+BAT combinations, and PFS and OS. Seventeen patients completed all study procedures and were evaluable for efficacy endpoints. **Table II** summarizes age, PBZ schedule, performance status, number of prior LOTs, HER2 status, total dose of HER2 BATs infused, patient status, treatment completion, and OS.

**Table II.**
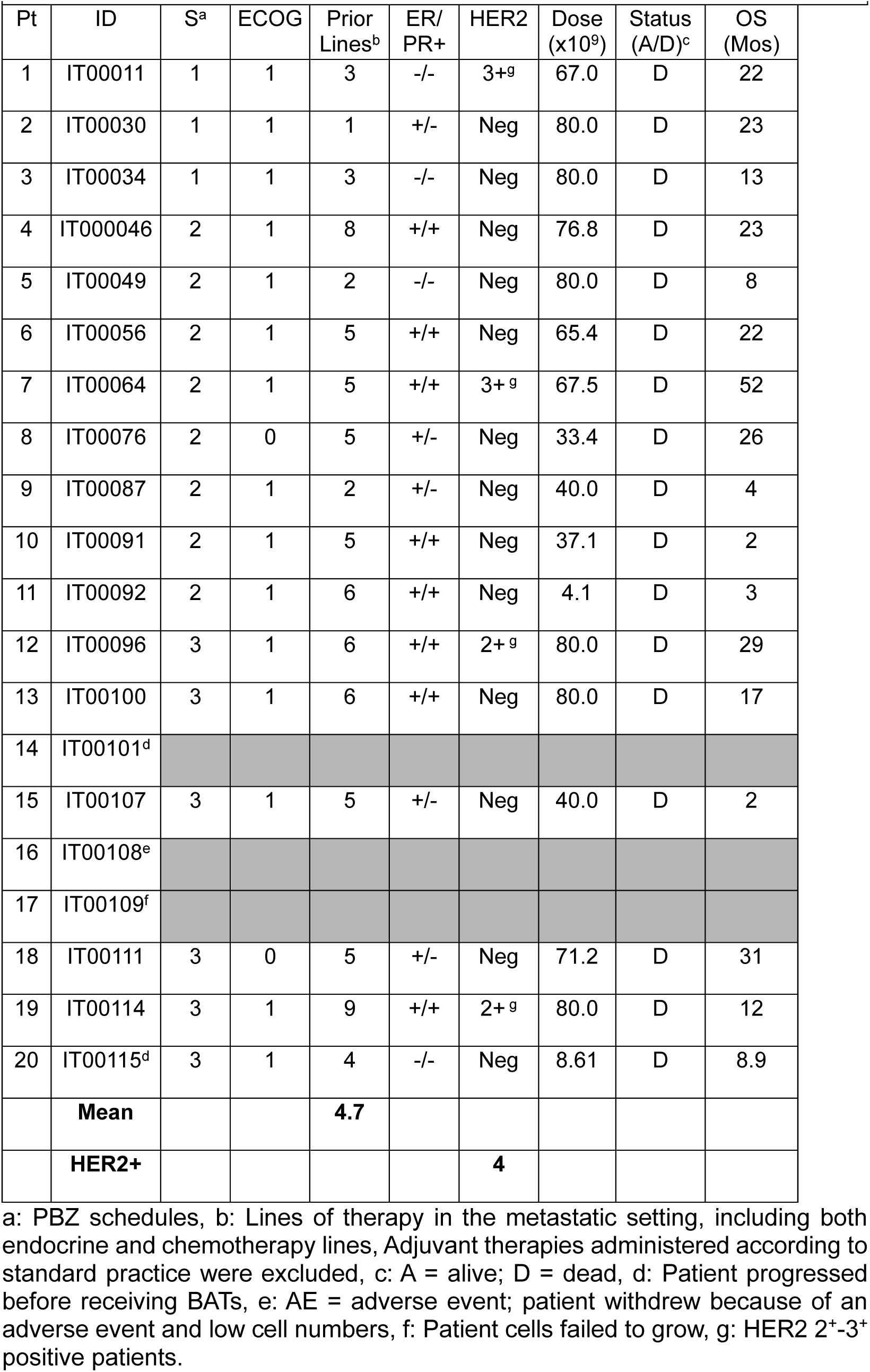
Patient Characteristics, Dose and Outcomes.

### Clinical Tolerability

Frozen HER2 BATs were thawed and infused intravenously at the bedside through a central venous access catheter in the outpatient clinic. Patients were observed for 6 hours and then discharged with follow-up instructions. The most common (>50% of patients) HER2 BAT–related toxicities were headache, nausea, hypertension, chills, fever, and hypotension (**Table III**). Four patients experienced grade 3 chills that improved with meperidine (Demerol), and 1 of 17 patients experienced transient grade 4 bronchospasm; 1 patient experienced lymphopenia.

**Table III.** Treatment Related Toxicities.

| **Reaction** | **# Patients Affected (% of patients) n=17** | **Total # of Episodes by Grade** |  |  |  |
|  |  | **1** | **2** | **3** | **4** |
|---|---|---|---|---|---|
| Headache | 15 (88%) | 40 | 14 |  |  |
| Chills | 14 (82%) | 26 | 25 |  |  |
| Hypotension | 13 (76%) | 32 | 18 | 2 |  |
| Nausea | 11 (65%) | 24 | 8 |  |  |
| Hypertension | 11 (65%) | 16 | 23 | 14 |  |
| Fever | 11 (65%) | 15 | 6 |  |  |
| Tachycardia | 9 (53%) | 24 | 1 |  |  |
| Fatigue | 7 (41%) | 16 | 2 |  |  |
| Vomiting | 5 (29%) | 8 | 2 |  |  |
| Night sweats | 3 (18%) | 4 |  |  |  |
| Decreased appetite | 3 (18%) | 5 |  |  |  |
| Hypocalcemia | 3 (18%) | 2 | 1 |  |  |
| Hypoxia | 3 (18%) | 3 |  | 2 |  |
| Infusion related reaction | 2 (12%) | 1 | 12 | 1 |  |
| Decreased platelets | 2 (12%) | 1 | 2 |  |  |
| Bradycardia | 2 (12%) | 2 |  |  |  |
| Atrial fibrillation | 1 (6%) |  | 2 |  |  |
| Elevated TSH | 1 (6%) |  | 1 |  |  |
| Bronchospasm | 1 (6%) |  |  |  | 1 |
| Somnolence | 1 (6%) |  | 1 |  |  |
| Elevated AST | 1 (6%) |  | 2 |  |  |
| Hypophosphatemia | 1 (6%) |  |  | 1 |  |
| Increased ALT | 1 (6%) | 1 |  |  |  |
| Hypokalemia | 1 (6%) | 1 |  |  |  |
| Hypomagnesemia | 1 (6%) | 1 |  |  |  |
| Anemia | 1 (6%) | 1 | 1 |  |  |
| Lymphopenia | 1 (6%) |  |  |  | 1 |
| Low total protein | 1 (6%) | 1 |  |  |  |
| Hypoalbuminemia | 1 (6%) | 1 |  |  |  |
| Decreased GFR | 1 (6%) | 1 |  |  |  |
| Anxiety | 1 (6%) |  | 1 |  |  |
| Mouth sore | 1 (6%) | 2 |  |  |  |
| Localized edema | 1 (6%) | 1 |  |  |  |
| Shortness of breath | 1 (6%) | 1 |  |  |  |
| Wheezing | 1 (6%) |  | 1 |  |  |
| Tremor | 1 (6%) | 1 |  |  |  |
| Peripheral neuropathy | 1 (6%) | 1 |  |  |  |
| Generalized pain | 1 (6%) | 1 | 2 |  |  |
| Bone pain | 1 (6%) | 1 |  |  |  |
| Joint pain | 1 (6%) | 2 |  |  |  |
| Abdominal pain | 1 (6%) | 2 |  |  |  |
| Eye disorders | 1 (6%) |  | 1 |  |  |
| Amnesia | 1 (6%) |  | 1 |  |  |
| Edema | 1 (6%) | 1 | 1 |  |  |
| Dehydration | 1 (6%) |  | 1 |  |  |
| Dysphagia | 1 (6%) | 1 |  |  |  |

### Clinical Responses

The best overall clinical responses included stable disease in 6 patients by RECIST. The median OS and PFS for the 17 evaluable patients, who had received a mean of 4.7 LOT, were 17.0 and 5.0 months, respectively (**Table II**). The mean OS for Schedule #1 (3 patients; mean 2.3 LOTs), Schedule #2 (8 patients; mean 4.75 LOTs), and Schedule #3 (6 patients; mean 5.83 LOTs) was 19.3, 17.5, and 16.7 months, respectively (**Table IV**).

**Table IV.** Profile of serum cytokines, chemokines and Other Factors.

|  |  |  |  | **IFN-γ EliSpots/10<sup>6</sup>PBMC** |  |  | **Cytokines (pg/ml)** |  |  |  |  | **Chemokines (pg/ml)** |  |  |  |  |  |  | **Other Factors (pg/ml)** |  |  |
| Patients | Unique ID | Schedule | OS | SKBR3 | MB231 | K562 | IFN-g | TNF-a | GM-CSF | IL-6 | IL-10 | IL-8 | IP-10 | MIP-1a | MIP-1b | MIP-3b | RANTES | GRO-α | CD40L | PDGFAB/BB | PDL-1 |
|---|---|---|---|---|---|---|---|---|---|---|---|---|---|---|---|---|---|---|---|---|---|
| 1 | IT00011 | 1 | 23 | 0 | 0 | 189 | 1.3 | 7 | 189 | 924 | 1501 | 1633 | 0 | 15 | 87 | 61 | 1.3x10<sup>6</sup> | 58 | 2326 | 822 | 78 |
| 2 | IT00030 | 1 | 30 | 0 | 0 | 0 | 0.4 | 0 | 5 | 1002 | 207 | 48 | 161 | 26 | 787 | 55 | 1.4x10<sup>6</sup> | 57 | 5056 | 9700 | 106 |
| 3 | IT00034 | 1 | 15 | 0 | 5 | 175 | 0 | 0 | 7 | 926 | 224 | 9x10<sup>6</sup> | 169 | 33 | 173 | 150 | 47073 | 116 | 7561 | 9500 | 94 |
|  | **Fraction +** |  |  | **0/3** | **1/3** | **2/3** | **1/3** | **1/3** | **3/3** | **3/3** | **3/3** | **3/3** | **2/3** | **3/3** | **3/3** | **3/3** | **3/3** | **3/3** | **3/3** | **3/3** | **3/3** |
|  | **Mean** |  |  | **0** | **2** | **121** | **0** | **2** | **67** | **951** | **644** | **3x10<sup>6</sup>** | **110** | **25** | **349** | **87** | **9.1x10<sup>6</sup>** | **77** | **4981** | **6674** | **94** |
| 4 | IT00046 | 2 | 26 | 0 | 0 | 0 | 2 | 0 | 0 | 0 | 90 | 186 | 0 | 2 | 0 | 0 | 0 | 45 | 0 | 105 | 62 |
| 5 | IT00049 | 2 | 10 | 0 | 0 | 0 | 0 | 21 | 38 | 385 | 276 | 128 | 134 | 28 | 186 | 0 | 1.3x10<sup>9</sup> | 143 | 6993 | 0 | 19 |
| 6 | IT00056 | 2 | 27 | 0 | 0 | 0 | 0.4 | 0 | 39 | 48 | 353 | 3.5x10<sup>4</sup> | 0 | 3 | 0 | 33 | 0 | 41 | 851 | 0 | 0 |
| 7 | IT00064 | 2 | 57 | 0 | 0 | 0 | 2 | 0 | 0 | 272 | 207 | 0 | 23 | 10 | 67 | 172 | 10835 | 4 | 0 | 0 | 26 |
| 8 | IT00076 | 2 | 56 | 308 | 1014 | 526 | 3 | 151 | 0 | 0 | 42 | 0 | 10 | 2 | 91 | 0 | 0 | 10 | 0 | 0 | 18 |
|  | **Fraction +** |  |  | **1/5** | **1/5** | **1/5** | **3/5** | **2/5** | **2/5** | **3/5** | **5/5** | **3/5** | **3/5** | **2/5** | **3/5** | **2/5** | **2/5** | **3/5** | **2/5** | **1/5** | **4/5** |
|  | **Mean** |  |  | **61.6** | **202** | **105** | **1.5** | **34** | **15** | **141** | **193** | **7185** | **33** | **9** | **69** | **68** | **2.7x10<sup>8</sup>** | **49** | **1568** | **21** | **25** |
| 12 | IT00096 | 3 | 31 | 1662 | 2992 | 6282 | 0 | 0 | 0 | 0 |  | 0 | 0 | 0 | 0 | 0 | 1.3x10<sup>6</sup> | 0 | 0 | 0 | 0 |
| 13 | IT00100 | 3 | 19 | 14 | 0 | 0 | 1.7 | 474 | 0 | 33 | 64 | 0 | 405 | 20 | 96 | 26 | 0 | 97 | 0 | 0 | 126 |
| 15 | IT00107 | 3 | 2 | 1288 | 2535 | 1878 | 0 | 0 | 0 | 0 |  | 0 | 0 | 0 | 0 | 0 | 0 | 0 | 0 | 0 | 0 |
| 18 | IT00111 | 3 | 29 | 1180 | 1637 | 2707 | 0.5 | 130 | 0 | 0 | 34 | 0 | 762 | 1 | 0 | 40 | 0 | 0 | 0 | 0 | 32 |
| 19 | IT00114 | 3 | 13 | 39 | 33 | 419 | 0 | 0 | 0 | 0 |  | 0 | 0 | 0 | 0 | 0 | 0 | 0 | 0 | 0 | 0 |
| 20 | IT00115 | 3 | 8.6 |  |  |  | 0 | 394 | 0 | 0 | 48 | 0 | 0 | 5 | 0 | 0 | 0 | 0 | 0 | 0 | 0 |
|  | **Fraction +** |  |  | **5/5** | **4/5** | **5/5** | **1/5** | **3/6** | **0/6** | **1/6** | **3/3** | **0/6** | **2/6** | **3/6** | **1/6** | **2/6** | **1/6** | **1/6** | **0/6** | **0/6** | **2/6** |
|  | **Mean** |  |  | **836** | **1449** | **2257** | **0** | **166** | **0** | **6** | **49** | **0** | **195** | **4.3** | **16** | **11** | **2.2x10<sup>5</sup>** | **16.6** | **0** | **0** | **26** |
|  | **p value** |  |  | **0.018** | **NS** | **NS** | **NS** | **NS** | **0.01** | **0.04** | **NS** | **0.018** | **NS** | **NS** | **0.04** | **NS** | **0.048** | **0.04** | **0.012** | **0.012** | **NS** |

The IFN-γ EliSpots and cytokine/chemokines values shown in Table IV represent 1 month after PBZ #3 only for all three schedules, and Fisher’s exact test was used for contingency comparisons. OS = overall survival (months); values <1.0 pg/mL were considered background. \*P values are from Fisher’s exact test comparing the proportion of positive versus negative patients in Schedule #1 versus Schedule #3. Fraction+ = fraction of patients with positive levels/number of patients in the schedule.

### T-Cell Phenotypes Following HER2 BAT Infusions

Immunophenotyping of PBMC obtained before and after therapy from 9/17 patients (rest of the patient samples did not have enough cells) is shown in **Fig. 2**. The proportion of CD3+ cells increased significantly at PreInf1 (p<0.01) and PreInf5 (p<0.02) compared with baseline (BL). No significant post-treatment changes were observed in NK cells, B cells, MDSCs (CD11b+CD33+HLA-DR−), CD4+ cells, CD8+ cells, or Tregs (CD4+CD25+CD127−) compared with baseline.

### Antitumor Immune Responses by Treatment Schedule

Overall specific CTL response by PBMCs against SK-BR-3 and MDA-MB-231 and K562 targets was measured by IFN-γ EliSpots. All responses were adjusted for the pretreatment baseline IFN-γ EliSpots were assessed after 24 hours of in vitro stimulation with breast cancer or NK-cell targets (**Fig. 3A**).

**Figure 3.**
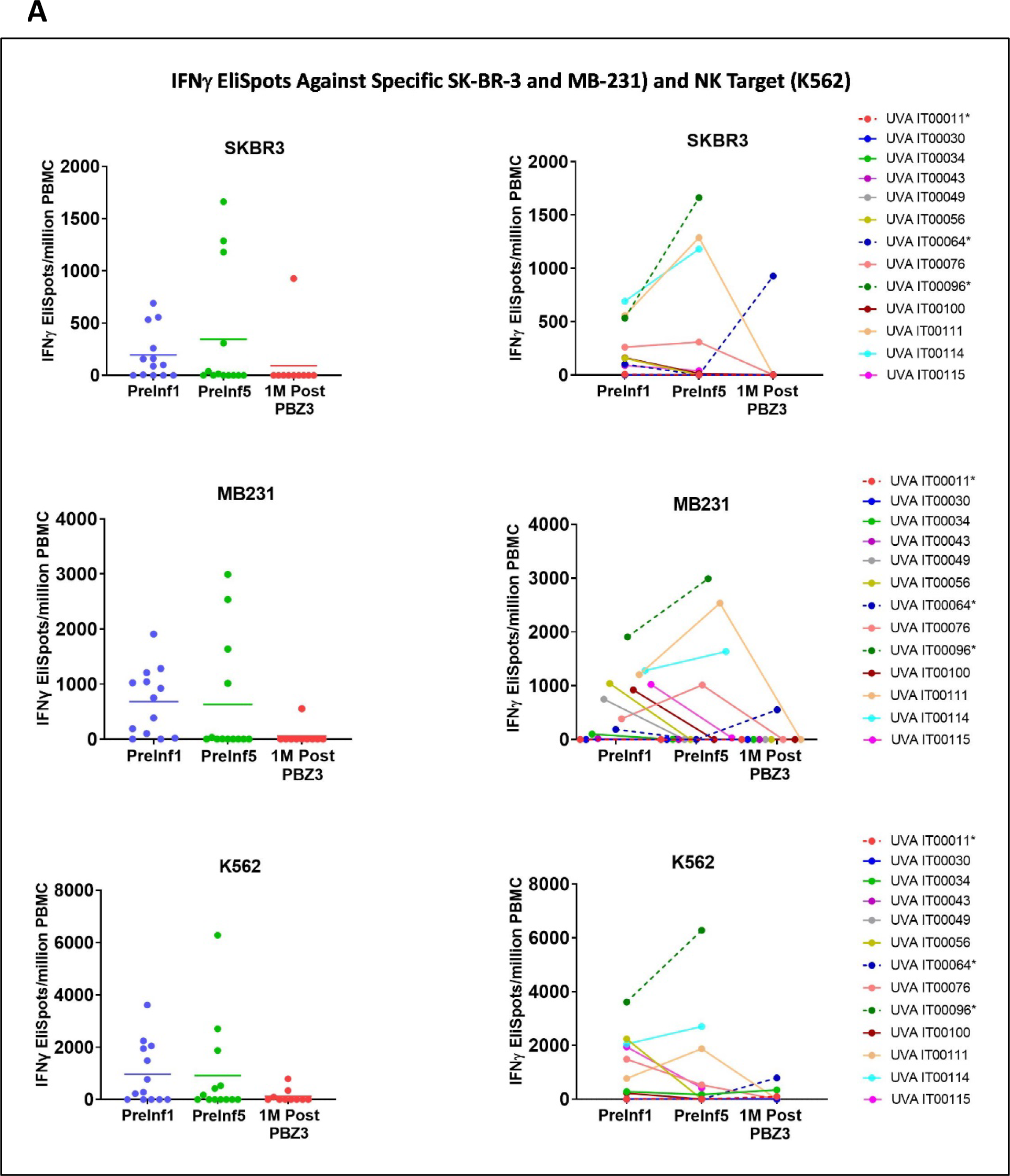
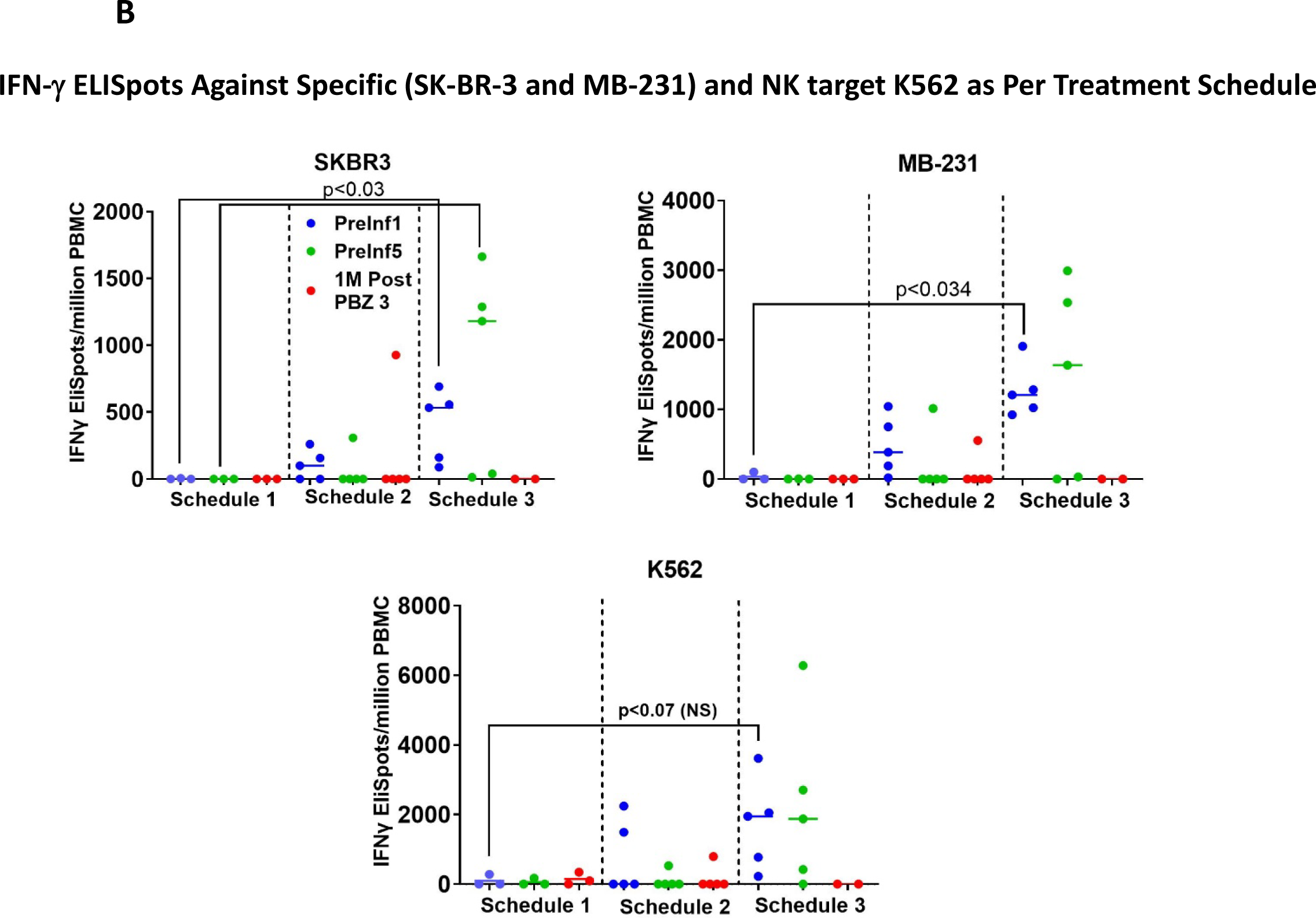
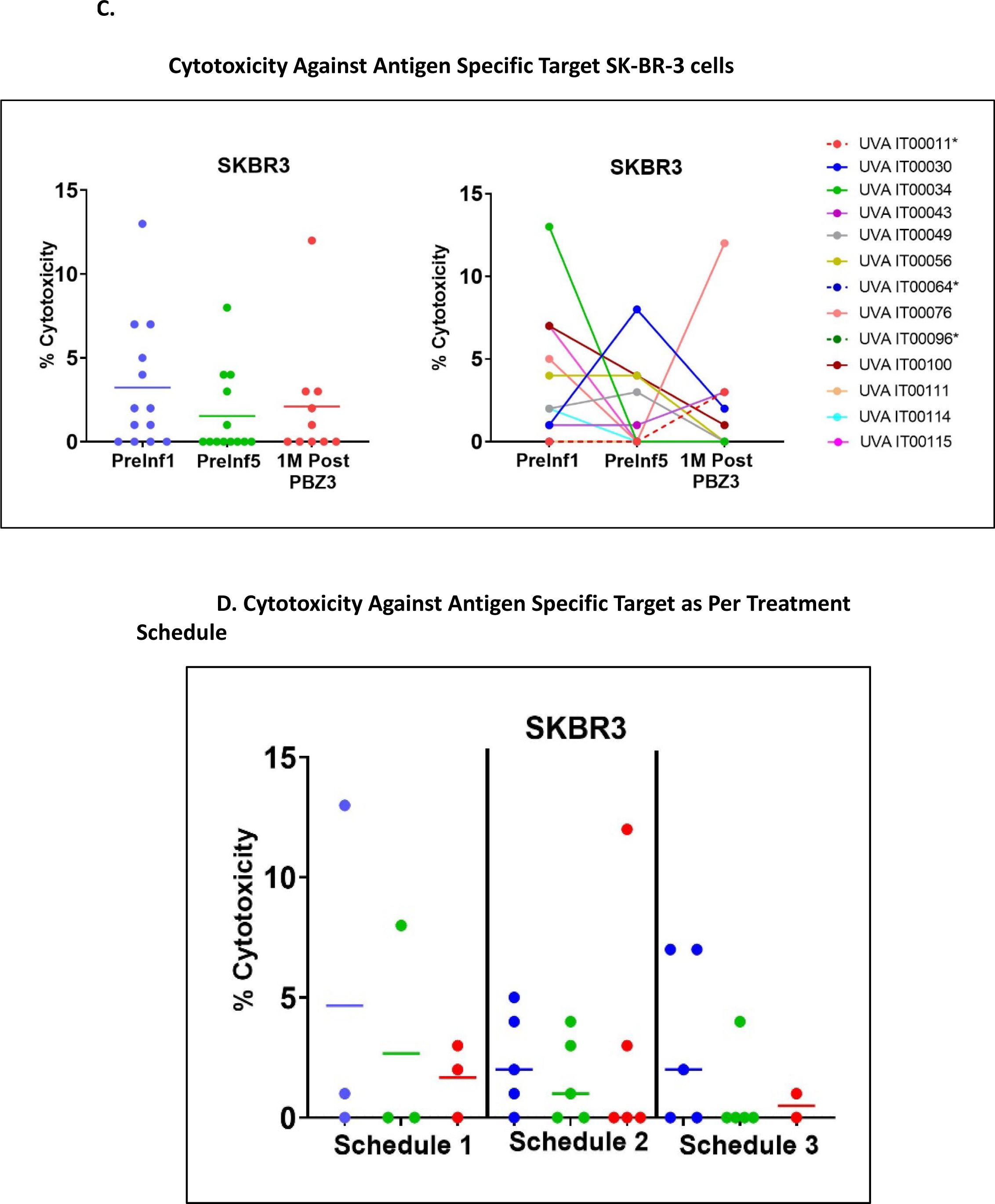
A. Antitumor Immune Responses. Shows IFN-γ EliSpot responses of PBMCs to the breast cancer cell lines SK-BR-3 (left upper panel) and MDA-MB-231 (left middle panel) and the NK-cell target K562 (left lower panel), evaluated at PreInf1, PreInf5, and 1 month after PBZ #3. The **right panels** for each target show individual patient responses. All data were corrected for baseline background. **3B:** Shows significantly enhanced IFN-γ EliSpot responses of PBMCs to SK-BR-3 (**left panel**) at PreInf1 (p<0.03) and PreInf5 (p<0.03) for schedule #3 compared to schedule #1. Likewise, IFN-γ EliSpot responses at PreInf1 (p<0.03) for schedule #3 were significantly higher compared to schedule #1 against MDA-MB-231 (**right panel**). No significant difference was observed for K562 (**lower panel**) based on treatment schedules. **3C:** Shows specific cytotoxicity mediated by patient PBMCs against ^51^Cr-labeled SK-BR-3 targets were tested at PreInf1, PreInf5, and 1 month after PBZ #3. **3D:** Shows treatment schedule-based breast cancer specific cytotoxicity by patient PBMCs against ^51^Cr-labeled SK-BR-3 targets.

When the same IFN-γ EliSpot response data were analyzed by treatment schedule (**Fig. 3B**), Schedule #1 showed no responses to SK-BR-3, MDA-MB-231, and K562. The IFN-γ EliSpots values shown in **Table IV** represent 1 month after PBZ #3 data only for all three schedules, and Fisher’s exact test was used for contingency comparisons. In Schedule #3, responses to SK-BR-3 increased significantly at PreInf1 and PreInf5 (p<0.035), MDA-MB-231 (PreInf1, p<0.034), and K562 (PreInf1, NS, p<0.07) with mean counts of 836, 1,449, and 2,257 spots/10^6^ PBMCs, respectively (**Table IV**). The proportion of patients with an IFN-γ EliSpot response to SK-BR-3 increased from 0/3 in Schedule #1 to 5/5 in Schedule #3 (Fisher’s exact p=0.018).

### Specific Cytotoxicity Against Breast Cancer and NK-Cell Targets

The IFN-γ EliSpot responses of PBMCs stimulated with SK-BR-3 were confirmed by specific killing measured by ^51^Cr release assay from SK-BR-3 targets at the designated time points (**Fig. 3C, left panel**). Individual patient responses (**Fig. 3C, right panel**) and responses by treatment schedule are shown in **Fig. 3D**. The specific cytotoxicity by ^51^Cr release assay supports the presence of tumor-specific CTL activity detected by IFN-γ EliSpots.

### Overall Effects of HER2 BATs and PBZ on Cytokines and Chemokines

Cytokines, chemokines, and other immune factors in serum from 13 patients were measured at baseline (BL), PreInf1, PreInf5, and 1 month after the last PBZ infusion. Values were corrected for background and baseline. Cytokines included IFN-γ, TNF-α, GM-CSF, IL-6, IL-8, and IL-10 (**Fig 4A, Panel A-E**); chemokines included IL-8, IP-10, MIP-1α (CCL3), MIP-1β (CCL4), MIP-3β, RANTES (CCL5), and GRO-α (CXCL1) (**Fig 4A, Panels F-L**); and other factors included CD40L, PDGF-AB/BB, and PD-L1 (**Fig. 4A, Panels M-O**). IFN-γ and TNF-α levels were significantly elevated at PreInf1, PreInf5, and 1 month after PBZ #3, with p values for IFN-γ of <0.04, <0.01, and <0.007, respectively, and p<0.03 for TNF-α at all three time points. IP-10 was borderline increased at PreInf5 (p=0.052). Several myeloid- and T-cell-recruiting chemokines were significantly increased, including MIP-1α at 1 month after PBZ #3 (p<0.015), MIP-1β at PreInf5 (p<0.01), MIP-3β at PreInf5 (p<0.024), and GRO-α at PreInf5 (p<0.03) and 1 month after PBZ #3 (p=0.009). PD-L1 was significantly elevated at PreInf5 (p=0.001) and 1 month after PBZ #3 (p=0.0005). These findings indicate that cytokines and chemokines associated with recruitment of effector T cells, monocytes, dendritic cells, and neutrophils were elevated during immunotherapy.

**Figure 4.**
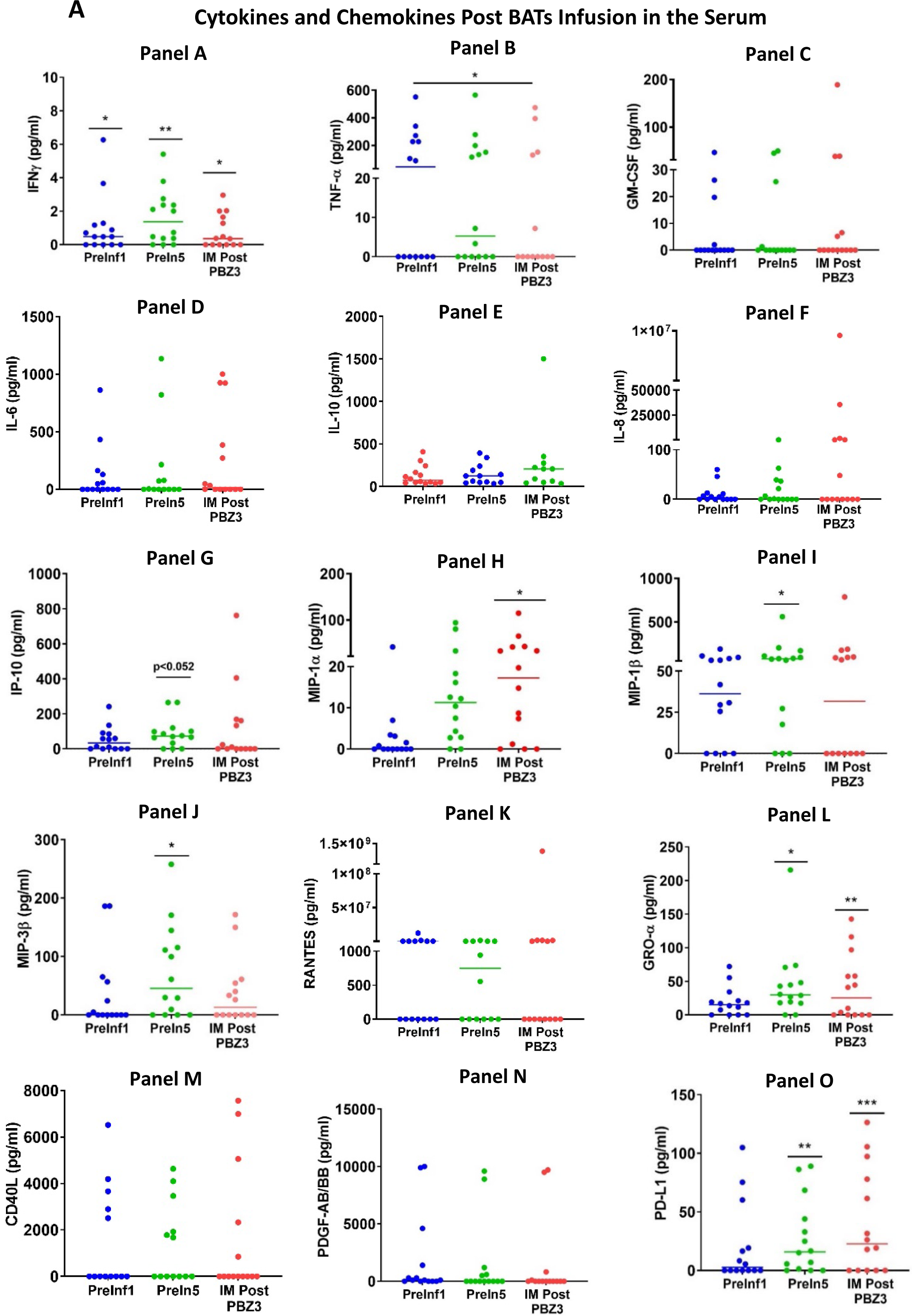
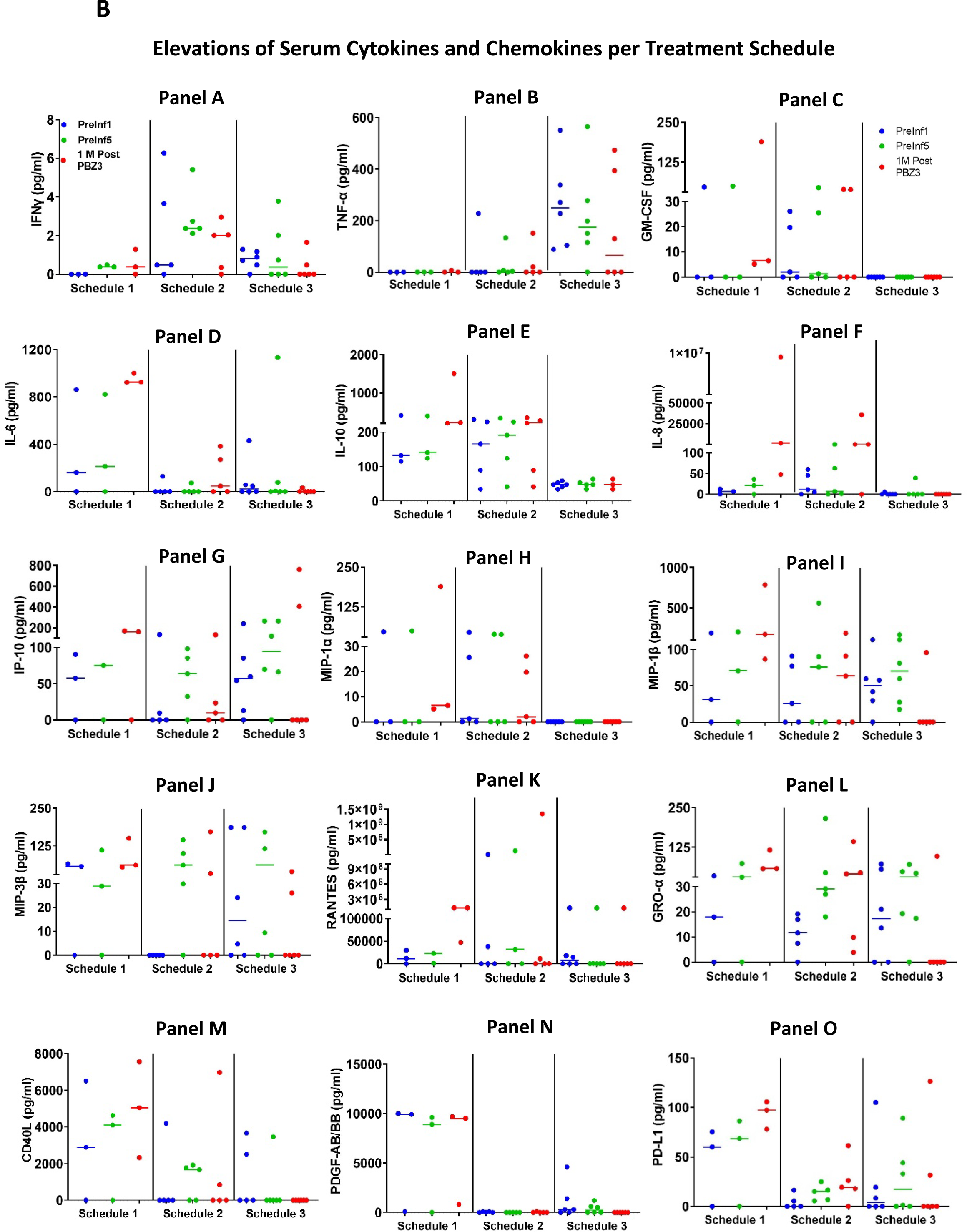
A: Profile of serum cytokines and chemokines. Analysis of sequential serum samples after HER2 BATs and PBZ treatment show significant increase in Th1 cytokine and chemokine levels of IFN-γ, TNF-α, IP-10, MIP-1α, MIP-1β, MIP-3β, GRO-α, and PD-L1 at PreInf1, PreInf5, and 1 month after PBZ #3 for all evaluable patients. Th1 cytokines, IFN-γ (PreInf1, p<0.04; PreInf5, p<0.007 and 1month post PBZ #3 p<0.01) and TNF-α (p<0.03) were significantly higher at indicated time points compared to baseline serum levels. None of the Th2 cytokines (IL-6 and IL-10) showed significant increase at any time points compared to baseline serum levels. Among chemokines IP-10 showed moderately high levels but were not significant (PreInf5, p<0.052). All other chemokines MIP-1α (1 month after PBZ #3, p<0.01), MIP-1β (PreInf5, p<0.01), MIP-3β (PreInf5, p<0.02), Gro-α (PreInf5, p<0.03, 1 month after PBZ #3, p<0.009) and PD-L1 (PreInf5, p<0.001; 1 month after PBZ #3, p<0.0005) increased significantly at indicated time points compared to baseline serum levels. **Figure 4B:** Shows selected cytokines, chemokines, and biomarkers modulated by immunotherapy, presented by treatment schedule.

### Profile of Cytokines and Chemokines by Treatment Schedule

Levels of IFN-γ, TNF-α, GM-CSF, IL-6, IL-10, IL-8, IP-10, MIP-1α, MIP-1β, MIP-3β, RANTES, GRO-α, CD40L, PDGF-AB/BB, and PD-L1 were plotted by treatment schedule (**Fig. 4B, panels A-O**). Results for each schedule are presented in **Table IV** as the proportion of patients with detectable levels one month after the last injection of PBZ and the corresponding mean levels. The cytokine and chemokine values shown in **Table IV** represent 1 month after PBZ #3 data for all three schedules, and Fisher’s exact test was used for contingency comparisons.

The proportions of patients with detectable IFN-γ, TNF-α, GM-CSF, IL-6, and IL-10 in schedule #1 were 1/3, 1/3, 3/3, 3/3 and 3/3 post therapy, respectively, with means of 0.6, 2.3, 67, 926, and 644 pg/ml, respectively (**Table IV**). In schedule #2 fractions of patients were 3/5, 2/5, 2/5, 3/5, and 5/5, respectively, with means of 1.5, 34, 5, 141, and 193 pg/ml, respectively, for IFN-γ, TNF-α, GM-CSF, IL-6, and IL-10. In schedule #3 fraction of patients with detectable levels for IFN-γ, TNF-α, GM-CSF, IL-6, and IL-10 were 1/5, 3/6, 0/6, 1/6, and 3/3, respectively, with means of 0, 166, 0, 6, and 49 pg/ml, respectively. For GM-CSF, IL-6, and IL-8, the fraction of patients (**Table IV**) significantly decreased from all patients in schedule #1 from 3/3 for all cytokines to 0/5, 1/6, and 0/6 in schedule #3 (p = 0.018, 0.048, and 0.018, respectively). All patients tested were positive for IL-10 (**Table IV**) with a mean that decreased from 644 pg/ml in Schedule #1 to 49 pg/ml in Schedule #3. The fraction of patients with TNF-α levels markedly increased from 1/3 to 3/6 with the mean increasing from 2 pg/ml in Schedule #1 to 166 pg/ml in Schedule #3 (**Table IV**). The data show that infusions of HER2 BATs in the absence of PBZ induces cytokines and addition of PBZ decreases production of immune suppressing GM-CSF, IL-6, IL-10 cytokines and chemokine IL-8.

The fraction of patients with detectable levels of IL-8, IP-10, MIP-1α. MIP-1β, MIP-3β, RANTES, and GRO-α **(Fig 4B, Panels F-L)** in Schedule #1 were 3/3, 2/3, 3/3, 3/3, 3/3, 3/3, and 3/3, respectively, with means of 3×10^6^,110, 25, 349, 87, 9 x 10^5^, and 77 pg/ml, respectively (**Table IV**). The fraction of patients with detectable levels of IL-8, IP-10, MIP-1α. MIP-1β, MIP-3β, MIP-3β, RANTES, and GRO-α in Schedule #2 were 3/5, 3/5, 2/5, 3/5, 2/5, 2/5, and 3/5, respectively, with means of 7185, 33, 9, 69, 68, 2.7 x 10^8^, and 49 pg/ml, respectively. The fraction of patients with detectable levels of IL-8, IP-10, MIP-1α. MIP-1β, MIP-3β, RANTES, and GRO-α in Schedule #3 were 0/6, 2/6, 3/6, 1/6, 2/6, 1/6, and 1/6 with 0, 195, 4.3, 16.0, 11, 2.2 x 10^5^, and 16.6 pg/ml, respectively. The mean levels MIP-1β, RANTES, and GRO-α decreased from Schedule #1 to Schedule #3; and the proportion of patients with levels of IL-8, MIP-1β, MIP-3β, RANTES, and GRO-α decreased from Schedule #1 to Schedule #3 (p = 0.048 for all). The proportion and mean levels of IP-10 remain nearly the same.

All patients (3/3) with detectable levels of CD40L **(Table IV**, **Fig 4B, Panel M**), PDGF-AB/BB (**Fig 4B**, **Panel N**), and PD-L1 (**Fig 4B, Panel O**) in Schedule #1 had mean levels of 4981, 9,746, 6674, and 94 pg/ml, respectively. The fraction of patients with detectable levels of CD40L, PDGF-AB/BB, and PD-L1 in Schedule #2 were 2/5, 1/5, and 4/5, respectively, with means of 1568, 21, and 25 pg/ml, respectively. The fraction of patients with detectable levels of CD40L, PDGF-AA, PDGF-AB/BB, and PD-L1 in Schedule #3 were 0/6, 0/6, and 2/6, respectively, with means of 0, 0, and 26 pg/ml, respectively. The proportion of patients and levels of with CD40L and PDGF-AB/BB significantly decreased from Schedule #1 to Schedule #3 (p = 0.012, respectively).

## Discussion

This phase I/II study demonstrated that treatment with HER2 BATs in combination with PBZ was safe and generally well tolerated in patients with MBC. Eight BATs infusions totaling approximately 80 billion cells were administered in the outpatient setting to each patient. Two grade 4 adverse events were reported, but no dose-limiting toxicities occurred. High-grade immune-related adverse events (irAEs) associated with checkpoint inhibition were not observed. The side effects were generally consistent with those previously reported with HER2 BATs and included grade 1-3 chills, headache, nausea, fatigue, hypertension, and hypotension. HER2 BATs combined with PBZ had a safety profile similar to that reported for HER2 BATs combined with PBZ in hormone-refractory prostate cancer (12) and reported in other PBZ-containing immunotherapy studies, including mesothelioma and DLBCL (13,15).

Median OS for all patients in the study was 17.0 months, despite a mean of approximately 4.7 lines of therapy in the metastatic setting. The TROPiCS-02 trial enrolled heavily pretreated patients with HR-positive HER2-negative MBC who had received 2-4 prior LOT and reported median OS of 14.4 months with sacituzumab govitecan versus 11.2 months with chemotherapy (16). In HER2-positive disease, the SOPHIA trial enrolled patients with HER2-positive MBC who had received at least two prior anti-HER2 regimens and reported median OS of 21.6 and 19.8 months in the two treatment arms (17). This compares with a mean OS of approximately 31.1 months among the three HER2-positive patients and 15.1 months in HER2-negative patients in the present study. The ASCENT trial compared sacituzumab govitecan with chemotherapy in patients with metastatic triple negative breast cancer (TNBC) who had received at least two prior chemotherapy regimens and reported median OS of 11.8 versus 6.9 months, respectively (18). The 17.0-month median OS observed in all patients (HER2- and HER2+ patients) in the present study is, therefore, noteworthy given the heavily pretreated population.

Despite the encouraging OS, median PFS was 5.0 months. The best overall response was stable disease in 6 (35%) patients, while 11 patients (65%) had progressive disease by RECIST. Because HER2 BATs and PBZ may require time to generate an effective immune response, and because immunotherapy may allow time for immune recovery after chemotherapy, longer-term antitumor activity may reflect immune recovery and/or development of treatment-induced antitumor immunity. Thus, OS may provide additional information about treatment benefit in this setting; however, this interpretation should be considered exploratory given the small, nonrandomized study population.

An objective of this study was to determine whether combining HER2 BATs with PBZ according to different schedules could identify a schedule that enhances antitumor responses in immunologically “cold” tumors. Schedule #3 showed the greatest IFN-γ EliSpot responses against breast cancer cell lines and K562 targets. The development of endogenous CTL and NK-cell responses provides evidence consistent with tumor targeting and an “in situ immunization” effect, suggesting that the combination of HER2 BATs and PBZ may promote conversion of immunologically “cold” tumors toward a more inflamed phenotype.

Overall analysis of PreIT (PreInf1) and MidIT (PreInf5) cytokine and chemokine levels demonstrated treatment-associated changes in immune signatures during therapy. TNF-α levels were significantly elevated at PreInf1, during therapy, and 1 month after the last PBZ infusion. Modestly elevated IP-10 levels were consistent with systemic Th1/cytotoxic immune activation. Increases in MIP-1α, MIP-1β, MIP-3β and GRO-α were consistent with chemokine-mediated recruitment of effector T cells, monocytes, dendritic cells, and neutrophils. These findings provided the rationale for examining the specific effects of PBZ according to treatment schedule.

The addition of PBZ modulated cytokine and chemokine levels induced by HER2 BAT infusions. The proportion of patients with detectable TNF-α and its mean level increased with the addition of PBZ, whereas the proportions and mean levels of GM-CSF, IL-6, and IL-10 decreased. Levels of MIP-1α, MIP-1β, and RANTES decreased, while levels of MIP-3β increased as the number of PBZ infusions increased. The proportions and mean levels of GRO-α, CD40L, PDGF-AB/BB, and PD-L1 also decreased from Schedule #1 to Schedule #3. Overall, these findings suggest that PBZ altered the immune cytokine and chemokine profile induced by HER2 BATs, with increased TNF-α and IFN-γ and decreased levels of several other soluble factors.

## Conclusion

This phase I/II study showed that treatment of patients with MBC with HER2 BATs in combination with a checkpoint inhibitor was safe and generally well tolerated, without high-grade immune-related adverse events. Median OS was comparable to reported studies of heavily pretreated MBC populations. Immune monitoring showed that the addition of PBZ, particularly in Schedule #3, was associated with increased endogenous CTL activity and serum TNF-α levels. These findings support further clinical evaluation of HER2 BATs combined with PBZ in breast cancer and other solid tumors.

## Data Availability

All data produced in the present study are available upon reasonable request to the authors

## Acknowledgements

We thank the patients who participated in this study and their families, as well as the nursing staff and study coordinators at the Emily Couric Clinical Cancer Center, for their contributions to the study. We thank Cancer Center Protocol Development Team, and Data Safety Team for the management of the protocol and/or regulatory requirements. We thank the Center for Human Therapeutics cGMP Core Facility for Product Manufacture and cryostorage of the product.

## Originality Disclosure

The data presented in this manuscript are original and have not been published elsewhere, except in the form of abstracts and poster presentations at symposia and meetings.

## References

1. R. L. Siegel, K. D. Miller, A. Jemal, Cancer statistics, 2016. CA Cancer J Clin 66, 7–30 (2016).

2. L. Gallicchio, T. P. Devasia, E. Tonorezos, M. A. Mollica, A. Mariotto, Estimation of the Number of Individuals Living With Metastatic Cancer in the United States. J Natl Cancer Inst 114, 1476– 1483 (2022).

3. F. Cardoso et al., Second and subsequent lines of chemotherapy for metastatic breast cancer: what did we learn in the last two decades? Ann Oncol 13, 197–207 (2002).HER2

4. D. Varghese et al., A real-world study of treatment sequences and second-line clinical outcomes in patients with HER2-positive metastatic breast cancer in US community practice. Int J Clin Oncol 29, 780–789 (2024).

5. M. Campone et al., Treatment patterns and clinical outcomes in chemotherapy-treated patients with HR+/HER2− metastatic breast cancer using real-world data in France and Germany. BMC Cancer 26, 316 (2026).

6. L. G. Lum et al., Targeted T-cell Therapy in Stage IV Breast Cancer: A Phase I Clinical Trial. Clin Cancer Res 21, 2305–2314 (2015).

7. L. G. Lum et al., Phase II clinical trial using anti-CD3 × anti-HER2 bispecific antibody armed activated T cells (HER2 BATs) consolidation therapy for HER2 negative (0–2+) metastatic breast cancer. J Immunother Cancer 9, e002194 (2021).

8. M. Sen et al., Use of anti-CD3 × anti-HER2/neu bispecific antibody for redirecting cytotoxicity of activated T cells toward HER2/neu+ tumors. J Hematother Stem Cell Res 10, 247–260 (2001).

9. S. Lee et al., A Real-World Efficacy and Safety of KEYNOTE-522 Regimen in Patients With Early Triple-Negative Breast Cancer. J Breast Cancer 29, 141–153 (2026).

10. J. Cortes et al., Pembrolizumab plus chemotherapy versus placebo plus chemotherapy for previously untreated locally recurrent inoperable or metastatic triple-negative breast cancer (KEYNOTE-355): a randomised, placebo-controlled, double-blind, phase 3 clinical trial. Lancet 396, 1817–1828 (2020).

11. S. A. Im et al., Results from the randomized KEYNOTE-355 study of pembrolizumab plus chemotherapy for Asian patients with advanced TNBC. NPJ Breast Cancer 10, 79 (2024).

12. U. N. Vaishampayan et al., Phase II Trial of Pembrolizumab and Anti-CD3 x Anti-HER2 Bispecific Antibody-Armed Activated T Cells in Metastatic Castration-Resistant Prostate Cancer. Clin Cancer Res 29, 122–133 (2023).

13. P. S. Adusumill, Zanudere, M.G., Riviere, I, Solomon, S.B. et al, Data from A Phase I Trial of Regional Mesothelin-Targeted CAR T-cell Therapy in Patients with Malignant Pleural Disease, in Combination with the Anti-PD1 Agent Pembrolizumab. (2021).

14. S. L. Maude et al., Chimeric antigen receptor T cells for sustained remissions in leukemia. N Engl J Med 371, 1507–1517 (2014).

15. W. Osborne, M. Marzolini, e. al, Phase I Alexander study of AUTO3, the first CD19/22 dual targeting CAR T cell therapy, with pembrolizumab in patients with relapsed/refractory (r/r) DLBCL. J Clin Oncol 38, 8001 (2020).

16. H. S. Rugo et al., Overall survival with sacituzumab govitecan in hormone receptor-positive and human epidermal growth factor receptor 2-negative metastatic breast cancer (TROPiCS-02): a randomised, open-label, multicentre, phase 3 trial. Lancet 402, 1423–1433 (2023).

17. H. S. Rugo et al., Efficacy of Margetuximab vs Trastuzumab in Patients With Pretreated ERBB2-Positive Advanced Breast Cancer: A Phase 3 Randomized Clinical Trial. JAMA Oncol 7, 573–584 (2021).

18. A. Bardia et al., Sacituzumab Govitecan in Metastatic Triple-Negative Breast Cancer. N Engl J Med 384, 1529–1541 (2021).

19. L. G. Lum et al., Targeted T-cell Therapy in Stage IV Breast Cancer: A Phase I Clinical Trial. Clin Cancer Res 21, 2305–2314 (2015).

20. J. Goldberg et al., The Immunology of Hormone Receptor Positive Breast Cancer. Front Immunol 12, 674192 (2021).

21. S. E. Stanton, S. Adams, M. L. Disis, Variation in the Incidence and Magnitude of Tumor-Infiltrating Lymphocytes in Breast Cancer Subtypes: A Systematic Review. JAMA Oncol 2, 1354–1360 (2016).

22. I. A. Vathiotis et al., Immune Checkpoint Blockade in Hormone Receptor-Positive Breast Cancer: Resistance Mechanisms and Future Perspectives. Clin Breast Cancer 22, 642–649 (2022).

23. M. T. Melissari et al., Immunotherapy in primary hormone-receptor positive breast cancer: A systematic review. Crit Rev Oncol Hematol 212, 104768 (2025).

24. J. O’Farrell, C. Lapp, H. Kuznia, M. Z. Afzal, The Role of Immunotherapy and Immune Modulators in Hormone-Positive Breast Cancer: Implications for Localized and Metastatic Disease. J Clin Med 14, (2025).

